# A CT-Based Score for Cognitive Impairment Risk After Intracerebral Hemorrhage

**DOI:** 10.64898/2026.12.16.26370706

**Authors:** Jin Herng Sim, Emma Min Shuen Toh, Kailaashnaath Vanniyarajan, Tun Min Foo, Guang Shian Leong, Ying Liang Low, Xi Zhen Low, Mervyn Jun Rui Lim

## Abstract

**Background:** Magnetic resonance imaging biomarkers have been associated with cognitive decline after intracerebral hemorrhage (ICH), but evidence for corresponding computed tomography (CT) biomarkers remains limited. We investigated associations of CT biomarkers of small vessel disease and neurodegeneration with post-stroke cognitive impairment (PSCI), and whether a composite score comprising these biomarkers improved PSCI discrimination beyond established ICH clinical scores.

**Methods:** We studied two cohorts of patients with spontaneous ICH (retrospective; n=246 and prospective; n=150). PSCI was defined as Montreal Cognitive Assessment (MoCA) score <22. White matter hypodensities (WMH), lacunes, and medial temporal atrophy (MTA) were assessed on CT. Associations with MoCA were evaluated using multivariable linear regression. Biomarkers were combined into a composite Cognitive Prediction Score and compared against the Original ICH Score (oICH), ICH Grading Scale (ICH-GS), and FUNC score for discriminating PSCI in the retrospective cohort, with validation on the unseen prospective cohort.

**Results:** At baseline, PSCI occurred in 215/394 (54.6%) patients across the pooled cohort. Severe WMH (β=−3.83; 95% CI, −5.86 to −1.80; P<0.001), ≥2 lacunes (β=−4.12; 95% CI, −6.09 to −2.15; P<0.001), higher MTA (β=−2.09; 95% CI, −2.90 to −1.29; P<0.001), and higher CPS (CPS 3: β=−6.29; 95% CI, −9.34 to −3.24; P<0.001) were associated with lower MoCA scores after multivariable adjustment. The Cognitive Prediction Score discriminated PSCI (AUC 0.715; 95% CI, 0.656–0.773) and improved the oICH (0.648 to 0.748; *P*<0.001), ICH-GS (0.671 to 0.733; *P*<0.001), and FUNC (0.644 to 0.744; *P*<0.001) scores. These results remained consistent when tested on the unseen prospective cohort, and also improved discrimination of PSCI at 3 months after ICH (all DeLong P<0.05).

**Conclusions:** CT biomarkers of small vessel disease and neurodegeneration were associated with cognitive impairment after ICH and provided good discrimination of PSCI beyond existing clinical scores.

## Introduction

Intracerebral hemorrhage (ICH) is a devastating form of stroke, with substantial mortality and disability among survivors.^1,2^ Cognitive impairment is a common and important long-term consequence of ICH – the incidence of new-onset dementia was 14.2% at 1 year and increased to 28.3% at 4 years.^3^ Although current guidelines recognize the importance of cognitive assessment after ICH, the optimal approach to screening and risk stratification remains uncertain.^4^ Consequently, cognitive outcomes remain underrecognized in routine ICH care and are not consistently incorporated into clinical prognostication, despite their implications for rehabilitation, discharge planning, and longer-term care.^5^

Early post-ICH cognitive impairment reflects both the location and severity of the acute hemorrhage, as well as pre-existing brain vulnerability, including cerebral small vessel disease and neurodegenerative changes.^6–8^ Previous studies have demonstrated associations between MRI biomarkers of pre-existing brain vulnerability and cognitive decline after ICH.^10,11^ Cerebral small vessel disease and neurodegenerative changes may contribute to cognitive vulnerability through complementary mechanisms. White matter hypodensities (WMH) reflect chronic small vessel injury and are associated with disruption of white matter integrity, while lacunes represent established small subcortical infarcts.^12–15^ Medial temporal atrophy (MTA) captures structural changes important for memory and is associated with neurodegenerative pathology.^16–18^ Together, these biomarkers may provide a broader assessment of pre-existing brain vulnerability than any individual imaging feature alone.

While previous studies have predominantly investigated these biomarkers using MRI, they may also be assessed using computed tomography (CT).^14,15^ Although MRI is more sensitive for microbleeds and perivascular spaces, it is not routinely obtained in ICH patients due to resource constraints and issues with patient tolerance. Acute CT therefore provides a pragmatic approach to identifying biomarkers of small vessel disease and atrophy, with prior studies demonstrating good CT-MRI agreement for these biomarkers.^19–22^ However, the associations between these CT biomarkers and post-ICH cognitive impairment, as well as the utility of combining them into a composite score remain uncertain.

In addition to its associations with cognitive impairment, the clinical utility of a composite CT biomarker score depends on whether it provides additional predictive information beyond established clinical and hemorrhage-related measures. Existing ICH clinical scores primarily predict mortality or global functional outcomes and do not incorporate imaging biomarkers of brain vulnerability.^23–25^ Although a few prediction models have been developed for post-ICH cognitive impairment, their generalizability remains uncertain.^26,27^ Furthermore, these models incorporate variables such as complications arising during the hospital stay, which may not be available at initial presentation.

We therefore aimed to evaluate the associations of CT-assessed WMH, lacunes, and MTA with early post-ICH cognitive impairment, both individually and as a composite Cognitive Prediction Score (CPS). The CPS combined these three biomarkers to capture complementary vascular and neurodegenerative biomarkers of brain vulnerability. We further assessed whether adding the CPS to established ICH clinical scores improved discrimination for early post-ICH cognitive impairment, and validated these findings in a prospective cohort.

## Methods

### Cohort Studies and Clinical Data

We investigated a retrospective and an ongoing prospective cohort of spontaneous ICH at the National University Hospital (NUH), Singapore. The retrospective cohort comprised consecutive patients admitted with spontaneous ICH between January 4, 2014, and December 29, 2020. Patients were eligible if they were aged ≥21 years and had spontaneous ICH confirmed on CT. Patients with hemorrhage secondary to an aneurysm or arteriovenous malformation, cerebral venous thrombosis, intracranial tumor, postoperative hemorrhage, or ischemic stroke were excluded. Discharge Montreal Cognitive Assessment (MoCA) scores were obtained from assessments administered by occupational therapists. Patients with pre-existing cognitive impairment or hydrocephalus that could interfere with reliable assessment of cerebral atrophy were excluded. Institutional IRB approval (DSRB 2021/00460) and a waiver of informed consent were obtained.

The prospective cohort comprised patients with spontaneous ICH recruited at NUH between August 13, 2021, and April 4, 2026. Patients were eligible if they were aged ≥21 years, had spontaneous ICH confirmed on baseline CT, had no major pre-existing cognitive deficits, and were able to communicate in English, Chinese, or Malay. Patients with hemorrhage secondary to trauma, intracranial tumor, ischemic stroke, vascular malformation, or other structural causes were excluded. MoCA was administered in the participant’s preferred language (English, Mandarin, or Malay) by trained members of the research team. MoCA was first administered within 1 month of baseline CT imaging, with an additional assessment at 3 months. Patients with incomplete clinical data or hydrocephalus were excluded.

Institutional IRB approval (DSRB 2021/00199) and written informed consent were obtained before all study assessments.

Data from both cohorts were pooled for the analysis of associations between CT biomarkers and baseline cognitive performance. For the evaluation of the discrimination of CPS, the retrospective cohort was used for score derivation, while the prospective cohort was used for independent validation. Early post-stroke cognitive impairment (PSCI) was defined as a MoCA score <22. Data on baseline characteristics (age, sex, race, pre-existing hypertension, atrial fibrillation, diabetes mellitus, prior ischemic or hemorrhagic stroke, antiplatelet or anticoagulant therapy), and acute stroke presentation (admission GCS, hematoma volume, hematoma location) were extracted from the electronic medical records. Hematoma volume was calculated using the bleed dimensions by applying the ABC/2 formula.^28^ This study was reported in accordance with the Strengthening the Reporting of Observational Studies in Epidemiology (STROBE) guidelines.

### Imaging Biomarkers

CT scans from both cohorts were visually assessed for WMH, lacunes, and MTA. L.Y.L. and L.X.Z. are board-certified radiologists (expert raters) while S.J.H. is a member of the study team trained at visual ratings of the CT imaging biomarkers (primary rater). Inter-rater reliability between the primary and expert reference raters was assessed using intraclass correlation coefficients (ICCs) using a two-way model with absolute agreement for single measures on 84 independently rated scans. After assessment of inter-rater reliability, S.J.H. proceeded to rate the rest of the scans for the retrospective and prospective cohorts. All raters were blinded to the clinical data and MoCA score of the patients.

Anterior and posterior white matter hypodensities (WMH) were rated visually using the Van Swieten scale with separate values of either 0, 1, or 2.^29^ Lacunes were visually identified and counted across all axial CT slices.^30^ Medial temporal atrophy (MTA) was assessed on an appropriate coronal CT slice with values of either 0, 1, 2, 3, or 4 via comparison to a visual scale.^30^ The composite Cognitive Prediction Score (CPS) comprised 1 point each for: severe WMH in either anterior or posterior regions; ≥2 lacunes; MTA exceeding the age-appropriate cutoff as established in prior literature. MTA cutoffs were as follows: ≥1.0 if between 50-64 years old, ≥1.5 if between 65-74 years old, ≥2.0 if between 75-84 years old. For patients outside these age ranges, the cutoff of the nearest age range was used.^18^ The CPS thus ranges from 0 to 3 (Figure 1).^13^

**Figure 1.**
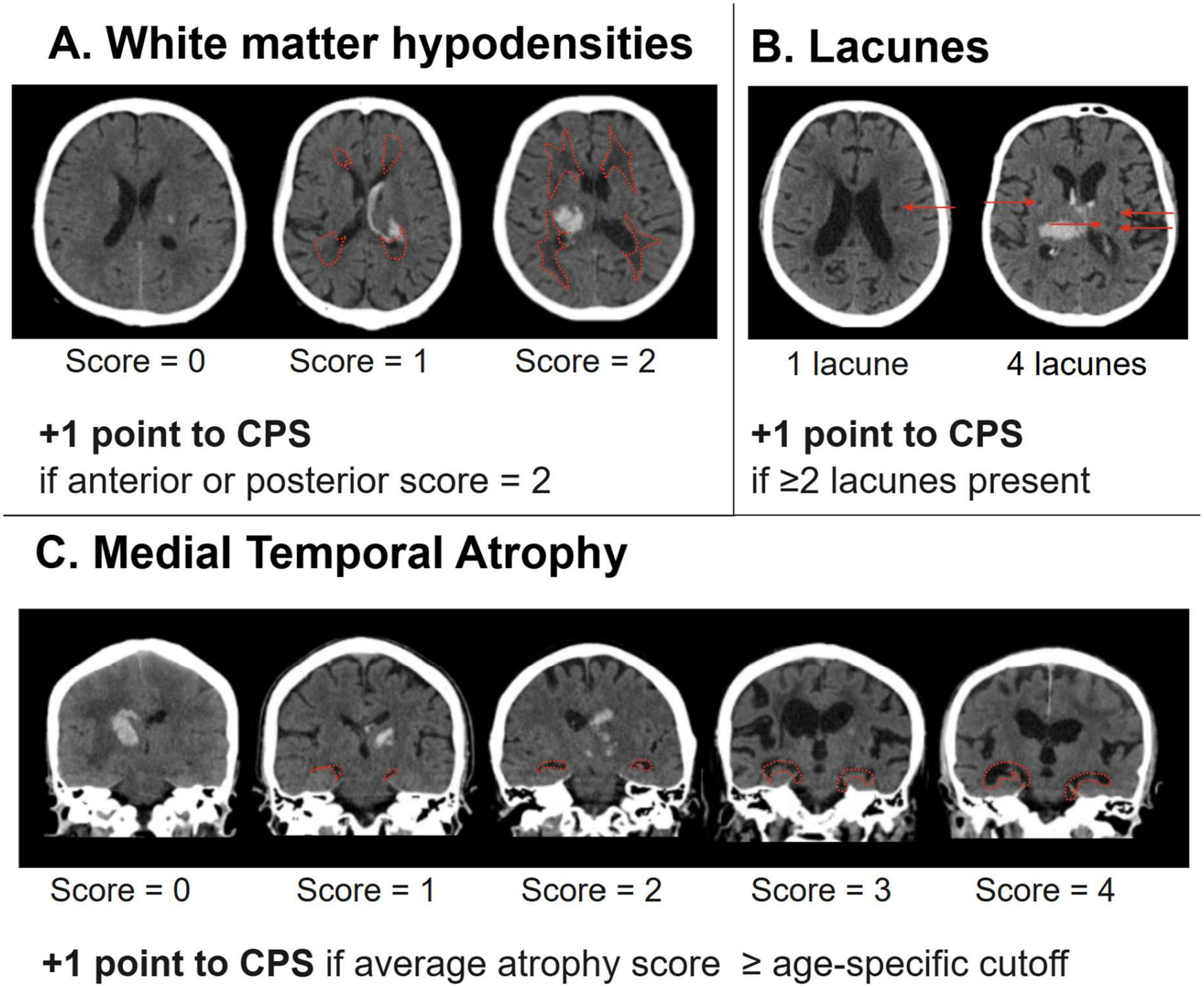
CT biomarker assessment and derivation of the Cognitive Prediction Score. Intraclass correlation coefficients (ICCs) and 95% confidence intervals indicate inter-rater reliability. Representative CT images illustrate (A) white matter hypodensities, ICC = 0.797 (95% CI, 0.704–0.863); (B) lacunes, ICC = 0.880 (95% CI, 0.821–0.921); and (C) medial temporal atrophy, ICC = 0.823 (95% CI, 0.740–0.882). Red annotations indicate representative imaging abnormalities. Each biomarker contributes 1 point to the Cognitive Prediction Score (CPS) when its prespecified threshold is met. The CPS is the sum of these three binary components (range, 0–3), with an overall ICC of 0.763 (95% CI, 0.655–0.840).

### Statistical analysis

Baseline characteristics were summarized as mean (SD) for continuous variables and n (%) for categorical variables. Continuous variables (age, admission GCS, hematoma volume, and MTA) were compared using independent-samples t-tests, and categorical variables (race, sex, cardiovascular risk factors, antithrombotic therapy, hematoma location, CPS, WMH, and lacunes) using Pearson’s χ² test. To assess potential selection bias, baseline demographic and clinical characteristics were compared between included and excluded patients in the retrospective cohort. Age, admission GCS, hematoma volume, and hematoma location were also compared between the retrospective and prospective cohorts to evaluate differences in the cohorts. To evaluate inter-rater reliability, intraclass correlation coefficients (ICCs) were calculated using the irr package in R with a two-way model, absolute agreement, and single-measure unit.

Multivariable linear regression was used to assess associations between individual CT biomarkers, CPS, and discharge MoCA score in the pooled retrospective and prospective cohorts. Covariates were prespecified for known confounders to cognitive impairment after ICH. Model 1 adjusted for age, sex, number of cardiovascular risk factors, and antithrombotic therapy. Model 2 additionally adjusted for admission GCS, hematoma volume, and hematoma location.^31^ False discovery rate (FDR) correction was applied using the Benjamini–Hochberg method to all regression P values reported across Models 1 and 2.^32^ Sensitivity analyses were run using multivariable regression in the retrospective cohort alone and in the pooled subgroup with available education data (with additional adjustment for years of education).

Receiver operating characteristic (ROC) analysis was performed to assess the discrimination of individual CPS components and the overall CPS for cognitive impairment in the retrospective cohort. ROC curves for the Original ICH Score,^33^ ICH-GS,^34^ and FUNC score^35^ were compared using DeLong’s test before and after addition of CPS. Components of each score are outlined in Supplementary Table S1. Combined clinical scores were calculated by numerically adding the CPS directly to each individual clinical score. The FUNC score was transformed so that higher scores indicated greater predicted vulnerability (11 – FUNC), consistent with the other scores. Optimal cutoffs were determined using Youden’s index, with corresponding sensitivity, specificity, positive predictive value, and negative predictive value computed. These cutoffs identified from the retrospective cohort were then evaluated in the independent prospective cohort at baseline and 3 months.

All analyses were performed using R version 4.5.0.^36^ All analyses used complete cases without imputation of missing data. Patients with missing outcome or required predictor data were excluded from the corresponding analyses.

## Results

### Cohort characteristics

Of 1212 patients screened for the retrospective cohort, 267 had a discharge MoCA score. We excluded 9 patients with pre-existing cognitive impairment and 12 with hydrocephalus, leaving 246 patients (20.2%) in the retrospective cohort (Figure 2A). Of these, 160 (65.0%) met criteria for PSCI. MoCA was administered at a median of 11 days after stroke (IQR, 6– 29 days). The prospective cohort comprised 166 patients. We excluded 13 patients due to incomplete clinical data or absent MoCA scores, and 3 with hydrocephalus, leaving 150 patients (90.4%) in the prospective cohort. Of these, 148 (98.7%) completed baseline MoCA assessment at a median of 4 days (IQR, 2–10 days) after ICH, and 96 (64.0%) completed MoCA assessment at 3 months (Figure 2B). 55 patients (37.2%) and 25 patients (26.0%) met criteria for PSCI at baseline and 3 months, respectively.

**Figure 2:**
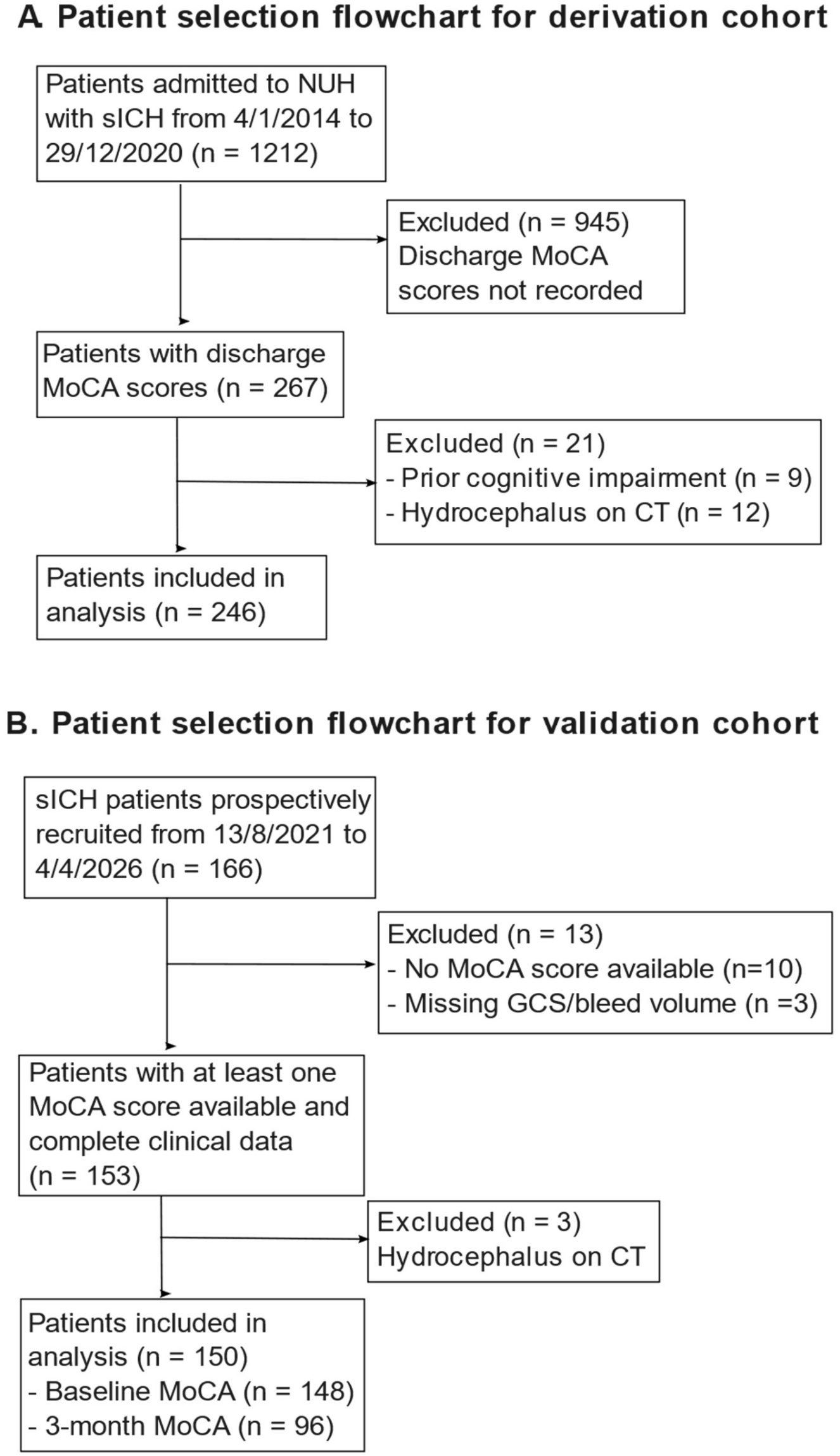
Study cohort selection flow diagrams showing patient selection for the (A) retrospective cohort and (B) independent prospective cohort. Exclusion criteria and corresponding patient counts are shown at each stage. Abbreviations: MoCA = Montreal Cognitive Assessment; ICH = intracerebral hemorrhage.

Compared with excluded patients, included patients in the retrospective cohort were younger (57.2 [12.5] vs 65.7 [14.5] years; P<0.001), had higher admission GCS (13.7 [2.1] vs 11.5 [4.0]; P<0.001), and had smaller hematoma volumes (16.6 [16.4] vs 27.5 [38.6] mL; P<0.001). Included patients were also less likely to receive antithrombotic therapy (19.9% vs 34.3%; P<0.001) (Supplementary Table S2).

Baseline characteristics of the pooled cohort according to PSCI status are shown in Table 1. Patients with PSCI were older than those without PSCI (59.8 [12.6] vs 54.4 [11.2] years; P<0.001), had lower admission GCS (13.6 [2.2] vs 14.6 [1.1]; P<0.001), and larger hematoma volumes (16.6 [16.9] vs 10.3 [11.4] mL; P<0.001). Patients with PSCI were also less likely to be male (60.9% vs 72.6%; P=0.015) and more likely to have received antithrombotic therapy (26.5% vs 14.0%; P=0.004). Regarding CT biomarkers, patients with PSCI had more severe WMH (WMH score 2: 22.3% vs 6.1%; P<0.001), more lacunes (≥2: 18.6% vs 6.7%; P=0.002), higher mean MTA scores (1.1 [0.9] vs 0.4 [0.7]; P<0.001), and higher CPS (CPS ≥2: 25.6% vs 6.1%; P<0.001).

**Table 1:** Baseline clinical characteristics of patients in the pooled cohort with baseline post-stroke cognitive impairment (PSCI) vs those who did not.

|  | **PSCI (n=215)** | **No PSCI (n= 179)** | **Total (n=394)** | **p-value** |
|---|---|---|---|---|
| **Patient demographics and clinical characteristics** |  |  |  |  |
| **Age, years** | 59.8 (12.6) | 54.4 (11.2) | 57.3 (12.3) | <0.001 |
| **Race** |  |  |  |  |
| Chinese | 151 (70.2) | 141 (78.8) | 292 (74.1) |  |
| Malay | 32 (14.9) | 20 (11.2) | 52 (13.2) |  |
| Indian | 11 (5.1) | 4 (2.2) | 15 (3.8) |  |
| Others | 21 (9.8) | 14 (7.8) | 35 (8.9) | 0.185 |
| **Sex, Male** | 131 (60.9) | 130 (72.6) | 261 (66.2) | 0.015 |
| **Number of cardiovascular risk factors** |  |  |  |  |
| 0 | 57 (26.5) | 57 (31.8) | 114 (28.9) |  |
| 1 | 85 (39.5) | 85 (47.5) | 170 (43.1) |  |
| 2 | 55 (25.6) | 28 (15.6) | 83 (21.1) |  |
| 3 | 15 (7.0) | 8 (4.5) | 23 (5.8) |  |
| 4 | 3 (1.4) | 1 (0.6) | 4 (1.0) | 0.069 |
| **On antithrombotic therapy** | 57 (26.5) | 25 (14.0) | 82 (20.8) | 0.004 |
| **Bleed characteristics on patient admission** |  |  |  |  |
| **GCS** | 13.6 (2.2) | 14.6 (1.1) | 14 (1.9) | <0.001 |
| **Bleed volume, mL** | 16.6 (16.9) | 10.3 (11.4) | 13.7 (14.9) | <0.001 |
| **Bleed location** |  |  |  |  |
| Deep brain | 161 (74.9) | 140 (78.2) | 301 (76.4) |  |
| Infratentorial | 21 (9.8) | 21 (11.7) | 42 (10.7) |  |
| Lobar | 33 (15.3) | 18 (10.1) | 51 (12.9) | 0.271 |
| **Cognitive Prediction Score components** |  |  |  |  |
| **Cognitive Prediction Score** |  |  |  |  |
| 0 | 75 (34.9) | 126 (70.4) | 201 (51.0) |  |
| 1 | 85 (39.5) | 42 (23.5) | 127 (32.2) |  |
| 2 | 37 (17.2) | 9 (5.0) | 46 (11.7) |  |
| 3 | 18 (8.4) | 2 (1.1) | 20 (5.1) | <0.001 |
| **Highest WMH score** |  |  |  |  |
| 0 | 85 (39.5) | 123 (68.7) | 208 (52.8) |  |
| 1 | 82 (38.1) | 45 (25.1) | 127 (32.2) |  |
| 2 | 48 (22.3) | 11 (6.1) | 59 (15.0) | <0.001 |
| **Number of lacunes** |  |  |  |  |
| 0 | 142 (66.0) | 142 (79.3) | 284 (72.1) |  |
| 1 | 33 (15.3) | 25 (14.0) | 58 (14.7) |  |
| 2+ | 40 (18.6) | 12 (6.7) | 52 (13.2) | 0.002 |
| **Average MTA score** | 1.1 (0.9) | 0.4 (0.7) | 0.8 (0.9) | <0.001 |

Cardiovascular risk factors are hypertension, diabetes, atrial fibrillation, prior ischemic or hemorrhagic stroke. Data are n (%) or mean (SD).

Baseline characteristics of the retrospective and prospective cohorts were compared in Supplementary Table S3. Mean age was similar between cohorts (57.2 [12.5] vs 57.6 [11.9] years; P=0.739). However, the prospective cohort had higher admission GCS (14.6 [1.2] vs 13.7 [2.1]; P<0.001) and smaller hematoma volumes (9.3 [11.1] vs 16.6 [16.4] mL; P<0.001). Hematoma location did not differ significantly between cohorts (P=0.364). The distribution of CPS differed significantly between cohorts (P=0.003), with a greater proportion of patients having CPS 0 in the prospective cohort (61.3% vs 45.1%). Mean MTA scores were also lower in the prospective cohort (0.7 [0.8] vs 0.9 [0.9]; P=0.007), whereas the distributions of WMH severity (P=0.993) and lacune burden (P=0.116) did not differ significantly.

### Associations with cognitive impairment

The pooled baseline association analysis included 394 patients with available MoCA scores (246 retrospective and 148 prospective patients). Associations between CT biomarkers and baseline MoCA scores in the pooled cohort are shown in Table 2. In the fully adjusted model, severe WMH (β=−3.83 [95% CI, −5.86 to −1.80]; P<0.001), ≥2 lacunes (β=−4.12 [95% CI, −6.09 to −2.15]; P<0.001), and higher MTA scores (β=−2.09 [95% CI, −2.90 to −1.29]; P<0.001) were significantly associated with lower MoCA scores after adjusting for confounders. Relative to CPS 0, CPS of 1 (β=−1.80 [95% CI, −3.21 to −0.39]; P=0.016), 2 (β=−5.16 [95% CI, −7.16 to −3.16]; P<0.001), and 3 (β=−6.29 [95% CI, −9.34 to −3.24]; P<0.001) were also significantly associated with lower MoCA scores. These associations remained significant when analyses were restricted to the retrospective cohort alone (n=246; Supplementary Table S4) and when further adjusted for number of years of education in those with available data (pooled cohort n=259; Supplementary Table S5).

**Table 2:** Associations between cognitive biomarkers and discharge MoCA scores in the pooled cohort.

| **Biomarker** | **Model 1** |  | **Model 2** |  |
|  | **β (95% CI)** | **p-value** | **β (95% CI)** | **p-value** |
|---|---|---|---|---|
| **WMH score** |  |  |  |  |
| 1 | -1.382 (-3.002 to 0.238) | 0.108 | -1.298 (-2.789 to 0.193) | 0.108 |
| 2 | -4.006 (-6.196 to -1.815) | 0.001 | -3.828 (-5.862 to -1.795) | <0.001 |
| **Lacunes** |  |  |  |  |
| 1 | -0.086 (-2.049 to 1.877) | 0.932 | -0.662 (-2.452 to 1.128) | 0.499 |
| 2+ | -3.514 (-5.648 to -1.381) | 0.002 | -4.119 (-6.087 to -2.152) | <0.001 |
| **Average MTA score** | -2.732 (-3.581 to -1.883) | <0.001 | -2.094 (-2.903 to -1.285) | <0.001 |
| **Cognitive Prediction Score** |  |  |  |  |
| 1 | -3.122 (-4.592 to -1.651) | <0.001 | -1.802 (-3.210 to -0.394) | 0.016 |
| 2 | -5.542 (-7.710 to -3.373) | <0.001 | -5.161 (-7.164 to -3.157) | <0.001 |
| 3 | -6.467 (-9.752 to -3.183) | <0.001 | -6.292 (-9.341 to -3.243) | <0.001 |

Reference categories for WMH score, lacune count, and Cognitive Prediction Score are 0. The β coefficient for average MTA represents the change in MoCA score per 1-unit increase in MTA score. P-values for regression coefficients were adjusted for multiple testing using the FDR procedure. Model 1 is adjusted for age, sex, number of cardiovascular risk factors (HTN, AF, DM, prior stroke), antithrombotic therapy. Model 2 is adjusted for age, sex, number of cardiovascular risk factors, antithrombotic therapy, GCS on admission, bleed volume on admission, and hematoma location.
Abbreviations: CPS = Cognitive Prediction Score; FDR = false discovery rate; GCS = Glasgow Coma Scale; MoCA = Montreal Cognitive Assessment; MTA = medial temporal atrophy; WMH = white matter hypodensities.

### Discrimination in the retrospective cohort

ROC analyses for CPS and established ICH clinical scores are shown in Table 3 and Figure 3. CPS had an AUC of 0.715 (95% CI, 0.656–0.773), compared with 0.648 for the Original ICH Score, 0.671 for ICH-GS, and 0.644 for FUNC. Addition of CPS significantly improved discrimination for all three established scores (all DeLong P<0.001). The highest AUC was observed for the Original ICH Score plus CPS (AUC 0.748; 95% CI, 0.690–0.807), followed by FUNC plus CPS (AUC 0.744; 95% CI, 0.686–0.802) and ICH-GS plus CPS (AUC 0.733; 95% CI, 0.673–0.794). The Original ICH Score plus CPS also had the highest Youden’s index (0.419) among the combined scores. AUCs for individual CPS components are reported in Supplementary Table S6.

**Figure 3.**
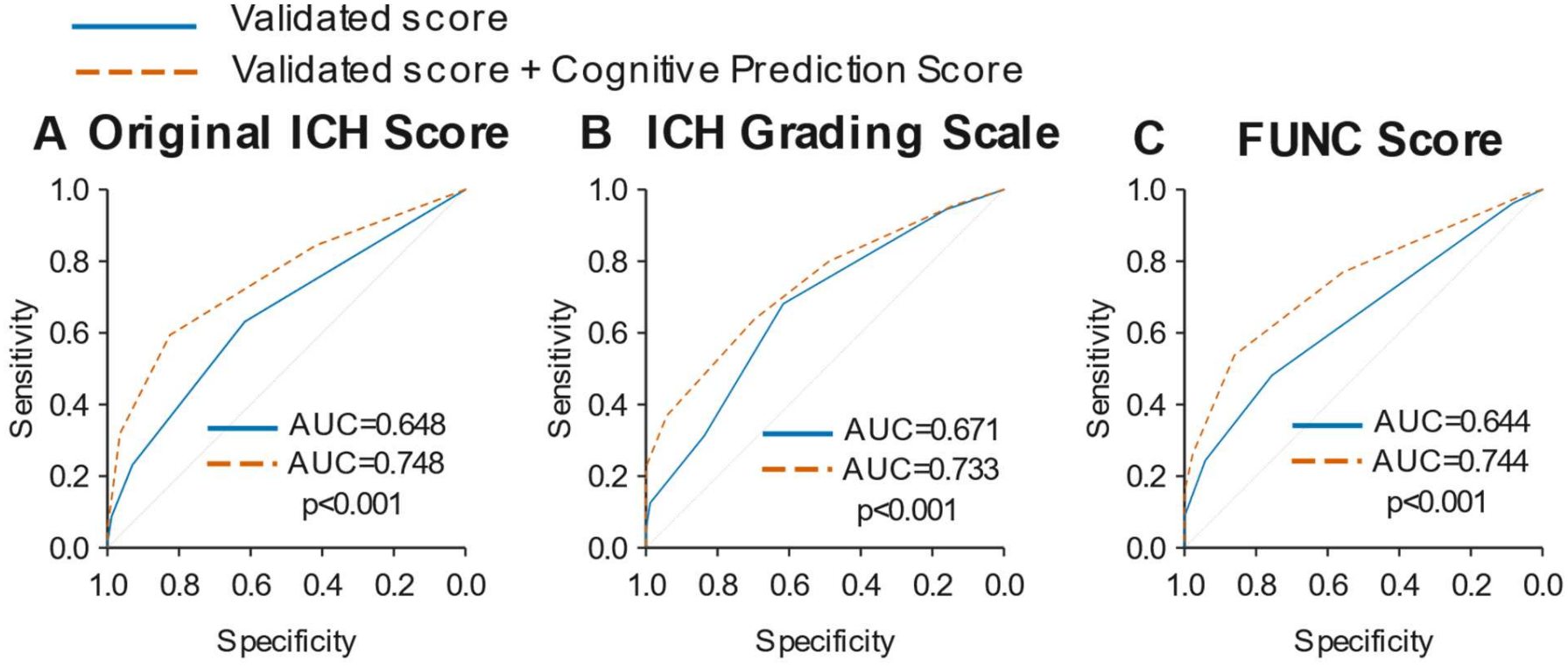
Discrimination of post-stroke cognitive impairment in the retrospective cohort. Receiver operating characteristic (ROC) curves comparing established ICH clinical scores before and after addition of the Cognitive Prediction Score (CPS): (A) original ICH score, (B) ICH Grading Scale, and (C) transformed FUNC score. Post-stroke cognitive impairment was defined as a discharge Montreal Cognitive Assessment score <22. Area under the curve (AUC) values are shown for each model. P-values represent paired DeLong tests comparing AUCs before and after addition of CPS.

**Table 3.** Discrimination of post-stroke cognitive impairment by clinical scores in the retrospective cohort.

|  | **Post-Stroke Cognitive Impairment** |  |  |  |  |  |  |  |  |
| **Clinical score** | **AUC** | **95% CI** | **p** | **YI** | **Threshold** | **Sens.** | **Spec.** | **PPV** | **NPV** |
|---|---|---|---|---|---|---|---|---|---|
| **CPS** | 0.715 | 0.656-0.773 | <0.001 | 0.379 | 0.5 | 0.681 | 0.698 | 0.807 | 0.541 |
| **oICH** | 0.648 | 0.584-0.711 | <0.001 | 0.248 | 0.5 | 0.631 | 0.616 | 0.754 | 0.473 |
| **oICH + CPS** | 0.748 | 0.690-0.807 | <0.001 | 0.419 | 1.5 | 0.594 | 0.826 | 0.864 | 0.522 |
| **ICH-GS** | 0.671 | 0.603-0.738 | <0.001 | 0.298 | 6.5 | 0.681 | 0.616 | 0.768 | 0.510 |
| **ICH-GS + CPS** | 0.733 | 0.673-0.794 | <0.001 | 0.335 | 7.5 | 0.637 | 0.698 | 0.797 | 0.508 |
| **FUNC** | 0.644 | 0.583-0.705 | <0.001 | 0.237 | 1.5 | 0.481 | 0.756 | 0.786 | 0.439 |
| **FUNC + CPS** | 0.744 | 0.686-0.802 | <0.001 | 0.398 | 2.5 | 0.537 | 0.860 | 0.878 | 0.500 |

Optimal thresholds were determined using Youden's index. P-values were FDR-adjusted. Abbreviations: AUC = area under the curve; CI = confidence interval; CPS = Cognitive Prediction Score; FDR = false discovery rate; ICH-GS = Intracerebral Hemorrhage Grading Scale; FUNC = transformed FUNC score; NPV = negative predictive value; oICH = original Intracerebral Hemorrhage Score; PPV = positive predictive value; PSCI = post-stroke cognitive impairment; Sens. = Sensitivity; Spec. = Specificity; YI = Youden's index.

### Prospective validation

In the prospective cohort, CPS had an AUC of 0.663 (95% CI, 0.579–0.746) at baseline and 0.740 (95% CI, 0.627–0.853) at 3 months for PSCI (Supplementary Tables S7 and S8). At baseline, addition of CPS significantly improved discrimination of the Original ICH Score (AUC 0.609 versus 0.706; P=0.013) and FUNC score (AUC 0.547 versus 0.660; P=0.002), but not ICH-GS (AUC 0.689 versus 0.731; P=0.134; Figure 4A–C). At 3 months, addition of CPS significantly improved discrimination of all three clinical scores: Original ICH Score (AUC 0.537 versus 0.752; P<0.001), ICH-GS (AUC 0.714 versus 0.809; P=0.018), and FUNC score (AUC 0.601 versus 0.729; P=0.005; Figure 4D–F). At the prespecified thresholds derived from the retrospective cohort, ICH-GS alone had the highest Youden’s index at baseline (0.370), whereas ICH-GS plus CPS had the highest Youden’s index at 3 months (0.466).

**Figure 4.**
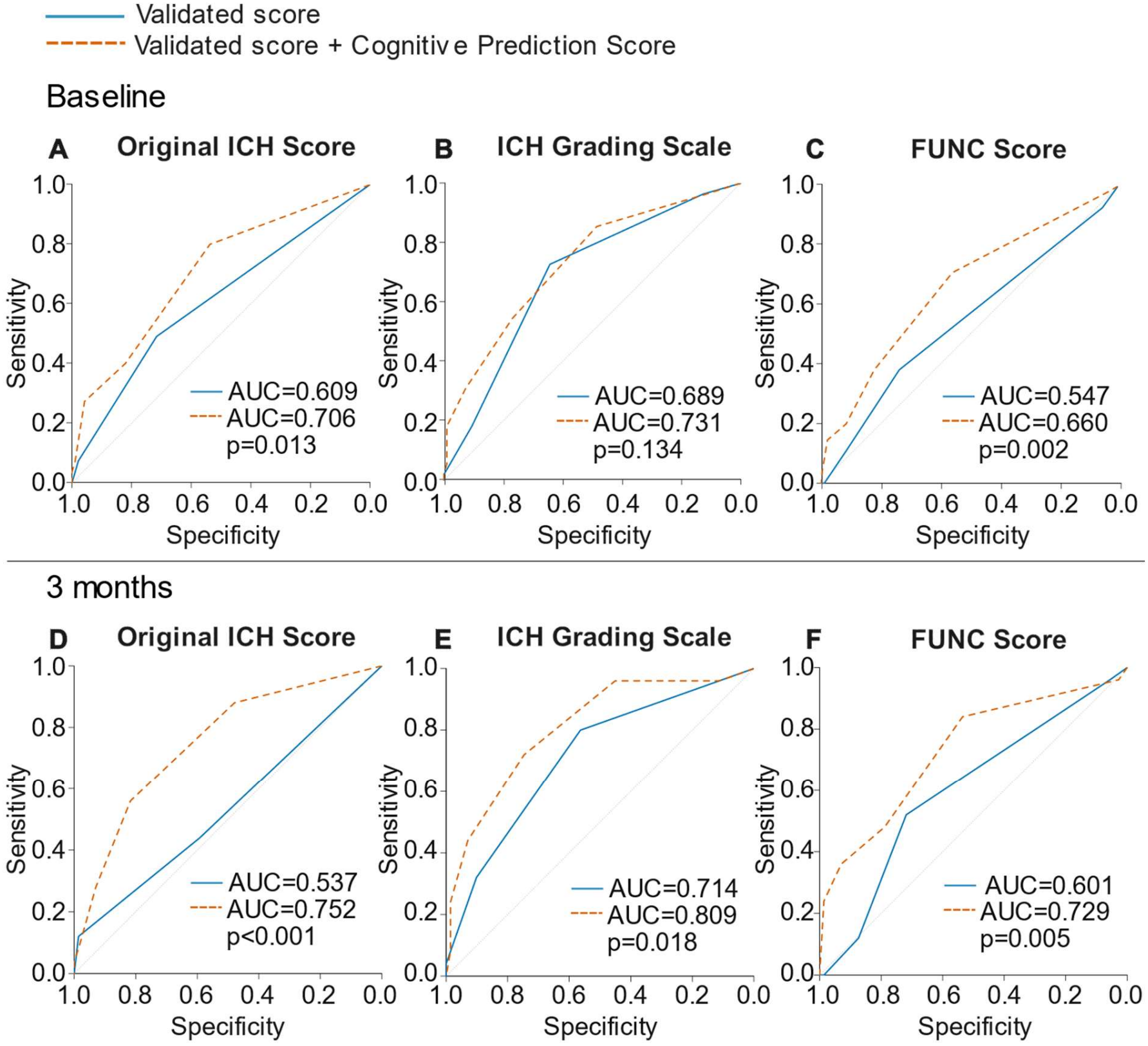
Discrimination of post-stroke cognitive impairment in the prospective cohort. Receiver operating characteristic (ROC) curves comparing established ICH clinical scores before and after addition of the Cognitive Prediction Score (CPS), using (A–C) baseline and (D–F) 3-month MoCA scores. Cognitive impairment was defined as a MoCA score <22 at the respective assessment. Area under the curve (AUC) values are shown for each model. P-values represent paired DeLong tests comparing AUCs before and after addition of CPS.

## Discussion

The principal finding of this study is that CT imaging biomarkers of pre-existing brain vulnerability were independently associated with early cognitive impairment. Addition of the CPS improved discrimination of the Original ICH score, ICH-GS, and FUNC score for cognitive impairment. In a prospective cohort, these findings were consistent for both baseline and 3-month cognitive outcomes.

The associations of WMH^10^, lacunes^10^, and MTA^37^ with lower MoCA scores were consistent with prior evidence linking vascular and neurodegenerative brain pathology to post-stroke cognitive impairment. These associations were observed in the pooled cohort and remained consistent in the retrospective cohort alone and after additional adjustment for years of education in the pooled education subgroup. Associations also persisted after adjustment for admission GCS, hematoma volume, and location, supporting an independent contribution of pre-existing brain vulnerability beyond the effects of the acute hemorrhage. The effect sizes of these associations were large, with CPS 2 and 3 associated with approximately 5–6-point lower discharge MoCA scores compared with CPS 0 in the pooled cohort. By comparison, previous research reported 1.4-point lower MoCA scores per decade of age and 0.8-point lower scores per additional 10 mL of hematoma volume after ICH.^9^ These findings show that CT biomarkers of pre-existing brain vulnerability are associated with substantial declines in early cognitive performance, with effects comparable or greater to acute markers of bleed severity. The CPS therefore provides a simple means of integrating complementary biomarkers of pre-existing brain vulnerability into a single measure of cognitive risk.

The value of the CPS is particularly relevant because established ICH clinical scores were developed primarily for mortality or functional outcomes and do not incorporate imaging biomarkers of pre-existing brain vulnerability.^38^ Addition of the CPS improved discrimination of all three established scores in the retrospective cohort. In the prospective cohort, significant improvement was retained for the Original ICH score and FUNC score at baseline, and for all three scores at 3-month follow-up, despite differences in stroke severity between the retrospective and prospective cohorts.

As the CPS involves assessing pre-existing biomarkers present on routine admission CT, it can help facilitate identification of early cognitive vulnerability during acute post-ICH recovery, before formal cognitive assessment is feasible. The CPS demonstrated a higher positive predictive value in the retrospective cohort, where PSCI was more prevalent, but a higher negative predictive value at 3 months in the prospective cohort, where PSCI prevalence was lower. This suggests that CPS may help stratify cognitive risk, rather than definitively confirm or exclude impairment. Such risk stratification could support targeted cognitive assessment and inform rehabilitation, caregiver counselling, and discharge planning. These findings may be most applicable to patients with mild to moderate hemorrhage and are clinically stable enough to undergo cognitive assessment and neurorehabilitation. Whether incorporating the CPS into routine ICH care improves recognition or management of cognitive impairment remains to be determined.

Several limitations warrant consideration. First, the study was conducted at a single center and generalizability to other populations remains uncertain. Second, the CPS assigned equal weight to three prespecified biomarkers, which improves simplicity and interpretability but may not reflect their relative contributions or potential interactions when discriminating PSCI. Finally, the study focused on early cognitive outcomes, and the relationship between CT-derived biomarkers and longer-term cognitive trajectories remains uncertain. Future multicenter studies should validate the CPS with longitudinal cognitive assessments and determine whether alternative weighting improves its performance.

## Conclusion

A simple CT-based Cognitive Prediction Score integrating white matter hypodensities, lacunes, and medial temporal atrophy was independently associated with early cognitive impairment after spontaneous ICH and improved discrimination beyond existing ICH clinical scores. These findings support the potential utility of routinely acquired CT to incorporate pre-existing brain vulnerability into cognitive risk stratification after ICH.

## Acknowledgments

We would like to thank Chew Jing Tung, Doreen Lau, and Nicholas Tan Kian Boon for their invaluable help with data collection, and Jaclyn Tan for her guidance with data analysis.

## Data availability

Deidentified data from the retrospective and prospective datasets will be made available upon reasonable request to.

Supplemental Material

Tables S1-S8 STROBE Checklist

## Nonstandard Abbreviations and Acronyms

• CPS: Cognitive Prediction Score
• FUNC: Functional Outcome in Patients with Primary Intracerebral Hemorrhage Score
• GCS: Glasgow Coma Scale
• ICH: Intracerebral Hemorrhage
• ICH-GS: Intracerebral Hemorrhage Grading Scale
• MoCA: Montreal Cognitive Assessment
• MTA: medial temporal atrophy
• oICH: Original Intracerebral Hemorrhage Score
• PSCI: post-stroke cognitive impairment
• WMH: white matter hypodensities

